# Variant-dependent fecal shedding improves wastewater informed estimation of infectious disease prevalence

**DOI:** 10.64898/2026.12.04.26369711

**Authors:** Stephen J. Beckett, Caitlin Cheung, Joshua S. Weitz

## Abstract

Real-time disease prevalence is challenging to estimate, hampering outbreak response efforts. Clinical cases can under-ascertain disease prevalence because they are biased by test availability, uptake, and towards symptomatic carriers. Community wastewater monitoring offers an alternative approach to estimate disease prevalence at scale. However, there are relatively few direct comparisons between wastewater-inferred and appropriately weighted community surveys, raising questions on whether wastewater signals can be used as more than qualitative indicators of spread and, instead, as real-time proxies for infection prevalence. Here, we utilize publicly available data in Scotland to aggregate and compare wastewater-inferred prevalence against large-scale household surveys of COVID-19. Leveraging a quasi-steady state approximation, we show zero-shot, parameter-free concordance between a wastewater-derived prevalence model compared against Community Infection Survey data in Scotland between October 3, 2020 and February 28, 2023. We then show that differences between wastewater and community survey signals can be explained in terms of differences in shedding rates associated with different viral variants. Our results support the need for calibrating wastewater based epidemiological studies against contemporary viral infections, supporting an integrated wastewater, household survey, and genomic surveillance approach to assessing population-level disease prevalence estimates.

## Introduction

Responding to infectious disease outbreaks can be challenging given that conventional disease surveillance methods are unable to directly measure real-time transmission dynamics. Instead, public health responses rely on proxies for the current outbreak intensity, e.g., measured in terms of documented cases, hospitalization admissions, and fatalities. Measures of outbreak intensity are often biased given limitations in the accessibility to, and availability of, and willingness to seek clinically validated testing. Delays between sampling and reporting results (to individuals and public health agencies) can limit the time-relevancy of responding to test information. Moreover, for many diseases (including COVID-19), many individuals exhibit asymptomatic or subclinical disease carriage which can lead to onward, silent transmission even as infections are not ascertained as cases (Davies et al., 2020; R. Li et al., 2020; Shaikh et al., 2023; Weitz, 2024).

A promising approach to measure disease prevalence at community levels is via wastewater based epidemiology; with a large increase in implementation of such approaches during the COVID-19 pandemic (Naughton et al., 2023). Wastewater measurements of SARS-CoV-2 genome markers provide community-level data (based on sewersheds), that can be used to indicate relative infectiousness within a community even when direct estimates are challenging. For example, during the COVID-19 pandemic, governments addressed challenges in sustaining centrally distributed PCR testing centers by promoting at-home rapid tests which aided individual decision making but was not necessarily collated to inform policy response. We also note diagnostic testing in lower and middle-income countries (LMICs) was generally poor during the COVID-19 pandemic, and that only 0.4% of the 3 billion COVID-19 tests performed through to mid-2022 were conducted in low-income regions – limiting the ability to act on this information (Budd et al., 2023). Hospitalizations and deaths provide more trustworthy indicators of disease burden, but these events – which public health seeks to minimize – occur substantially after initial pathogen exposure and transmission; reducing the timeliness of potential responses. Wastewater data is both (potentially) logistically easier, and less expensive to collect than (repeated) mass individual-level testing for the purposes of estimating infection prevalence.

Measuring infection prevalence is useful for assessing logistical clinical needs and deployment of necessary medical equipment, in anticipation of burdens on hospitals; and can also be used to inform planning, both by individuals and decision makers, by serving as a key indicator for estimating community exposure risk (Chande et al., 2020). Such information is also of importance for the consideration of constraining epidemiological models. Multiple studies have attempted to use wastewater to assess correlations between wastewater measurements and clinical cases, and to provide clinically relevant information; additionally, several modeling approaches have been developed to couple epidemic and wastewater dynamics (Bi et al., 2026; Johnson et al., 2026; Leslie et al., 2022; McMahan et al., 2021; Pant et al., 2025; Phan et al., 2023; Schmid et al., 2025). However, despite these advances there are limited attempts to benchmark wastewater estimates of disease prevalence, though see integrated neural compartment modeling linking wastewater and cohort testing data in Germany (Schmid et al., 2026). Interpretation of wastewater data can be challenging due to changes in population dynamics, sewer flow rates (e.g., seasonal variation, and under adverse weather), and changes in viral shedding between individuals or across viral variants (Fang et al., 2022; X. Li et al., 2021; Prasek et al., 2023; Scorza et al., 2022). In particular, Prasek et al., 2023 find evidence to suggest that those infected with the Delta variant shed more virus than those with either Alpha, or Omicron infections, and Schill et al., 2023 find less viral RNA per case associated with Omicron BA.1 than either Alpha or Delta.

These studies suggest the potential challenge to interpretations made using variant-agnostic approaches. Here, we assess how prevalence estimates from wastewater measurements compare to COVID-19 infections by leveraging a unique opportunity afforded by the joint availability of longitudinal household surveys across 2020 - 2024 and wastewater data at both national and subnational scales in Scotland (for a broader review of differences in wastewater surveillance across the United Kingdom see Wade et al., 2022). As we show, by connecting mechanistic models of viral shedding with wastewater flow, it is possible to obtain quantitative estimates of disease prevalence and to identify the role of variants in shaping the quantitative link between wastewater signal and transmission.

## Methods

### Data preparation and aggregation

Data analysis and processing was performed in R v4.5.3. All analysis code is archived (Beckett et al., 2026) and available at https://github.com/sjbeckett/WBE_COVID19_variants. SARS-CoV-2 wastewater data was obtained from the Scottish Environment Protection Agency (SEPA) RNA monitoring dashboard (https://informatics.sepa.org.uk/RNAmonitoring/ last accessed 23 May 2025). This data comes from 121 WWTP sites representing all 14 of the regional National Health Service (NHS) Boards and dates from May 2020 through July 2024. Data for SARS-CoV-2 N1 gene copies measured in time-composite samples by RT-qPCR are reported as wastewater concentration (gc/L) which can be converted to wastewater viral load (gc/person) by multiplying by an assumed flow rate. We used a concurrent wastewater dataset (measurements from May 2020 to February 2022) to analyze and develop a data-driven model of wastewater flow rates (Scorza et al., 2022).

To analyze data at the national or regional levels, site-level data was aggregated by means of population-weighted averages based on catchment area populations. For the purposes of our subnational analysis we consolidated wastewater site data to the regions used by the Community COVID-19 infection survey (see Figure 2a).

We also collected 7-day nationally averaged wastewater data from the Public Health Scotland (PHS) dashboard: *Viral Respiratory Diseases (including Influenza and COVID-19) Surveillance in Scotland* (https://scotland.shinyapps.io/phs-respiratory-covid-19/ last accessed 23 May 2025).

Community COVID-19 infection data was obtained from the Office for National Statistics Coronavirus (COVID-19) Infection Survey (CIS). This data represents a longitudinal household survey with results reported as the estimated average percentage of the population who would PCR-test positive for COVID-19 in (typically) sub-weekly time periods, as interpreted via a Bayesian multi-level regression poststratification model (Pouwels et al., 2021; https://www.ons.gov.uk/peoplepopulationandcommunity/healthandsocialcare/conditionsanddiseases/methodologies/covid19infectionsurveypilotmethodsandfurtherinformation, last accessed 24 November 2026). Data is recorded from October 2020 through February 2023 (https://www.ons.gov.uk/peoplepopulationandcommunity/healthandsocialcare/conditionsanddiseases/datasets/covid19infectionsurveyscotland, last accessed 23 May 2025). Subnational data was collated from individual CIS updates during this period (last accessed 29 April 2024). An additional Winter Coronavirus (COVID-19) Infection Survey using LFD tests took place between November 2023 and March 2024 (https://www.ons.gov.uk/peoplepopulationandcommunity/healthandsocialcare/conditionsanddiseases/datasets/wintercoronaviruscovid19infectionstudyenglandandscotland, last accessed 23 May 2025), which did not contain subnational data. Data from these community infection surveys models the percentage of the total population who would test positive for COVID-19, which differs from prevalence as it does not account for test sensitivity and specificity.

Scotland case, testing, and hospital admission data was acquired from Public Health Scotland’s COVID-19 archive on the Scottish Health and Social Care Open Data (https://www.opendata.nhs.scot/dataset/covid-19-in-scotland, last accessed 23 May 2025). UK COVID-19 variant data was obtained from the CoVariants project: https://covariants.org, last accessed 30 May 2025 (Hodcroft, 2021).

### Cross-correlation analysis

Cross-correlation analysis was performed to assess whether wastewater signals appear to leading or lagging indicators of other timeseries – as assessed by measuring the correlation between two timeseries, *T*_1_ and *T*_2_, with time shift *τ* as *r* = corr (*T*_1_(*t*), T_2_(*t* + *τ*)). The wastewater datasets do not contain data for every date in the record; for robustness we compare cross-correlation analysis with and without filling these gaps via linear interpolation.

### Modeling wastewater flow rates

We used a linear model to relate flow rates, *F* , to sewershed population, *P* , with a yearly periodic effect modeled with a cosine function modulated by day of year *D*,

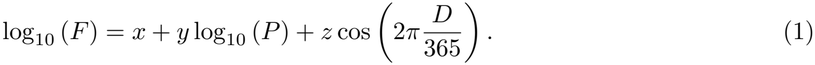

Applying this linear model (Equation 1) to the Scotland wastewater dataset of Scorza et al., 2022, we find estimated coefficients: *x* = 2.89 [2.84 − 2.93], *y* = 0.96 [0.95 − 0.97], *z* = 0.12 [0.11 − 0.13] with each evaluated as statistically significant at *p <* 0.0001. This model has *R*^2^ = 0.91, *AIC* = −1565.3 and was judged to perform better than a linear model without the periodic component (*x* = 2.99 [2.98 − 2.94], *y* = 0.95 [0.94 − 0.96], *z* = 0, *R*^2^ = 0.895, *AIC* = −1043.59); and periodic models additionally incorporating a sine component (in which this component estimate was not found to be statistically significantly different from 0, results not shown). Evaluation of Equation 1 and comparisons with England estimates of flow rates of 400 L/person/day (Morvan et al., 2022) are made in Figure S1.

### Wastewater prevalence estimator

Following (Ahmed et al., 2020; McMahan et al., 2021) we define an approximation for the fraction of infectious individuals in a population at time *t*, *Î*(*t*), by first assuming that the measured daily concentration of viral copies in wastewater must balance with viral copies shed by infectious individuals:

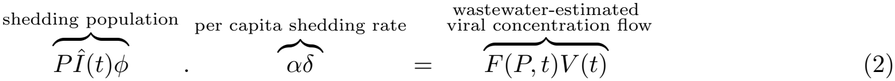

such that

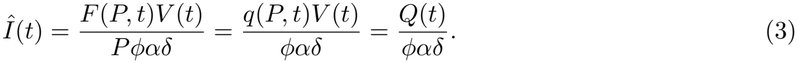

In Equation 3, as before *P* is the sewershed population, *ϕ* represents the percentage of individuals who shed SARS-CoV-2 in their feces, estimated at 49.2% (Natarajan et al., 2022) (within ranges identified via metaanalyses (X. Li et al., 2021; van Doorn et al., 2020)), *α* is the assumed amount of feces produced by a person per day of 128 g-feces/person/day (Rose et al., 2015), *δ* is the per infected individual fecal viral shedding rate estimated at 4.48 *×* 10^7^ gc/g-feces (Phan et al., 2023), and the composite daily concentration is represented by *V* (*t*) in units of genome copies per Litre (gc/L). The flow rate, *F* (L/day), as a function of population and time shown in Equation 1 could be modified to match appropriate assumptions and data in other contexts. We additionally define *q* to represent the population-normalized mean sewage flow rate (*q* = *F/P* ) in units of L/person/day and *Q*(*t*) = *q*(*t*)*V* (*t*) to denote the daily flow-integrated viral concentration (as recorded in the PHS data). We further modify Equation 3 to consider spatial aggregation over each reporting sewershed at time *t*, noting that not all sites report on all days. Using a population-weighted summation for each reporting sewershed *i*:

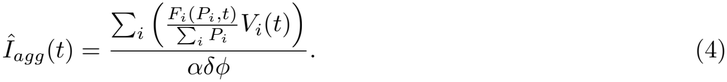

### Assessing wastewater and household survey disease prevalence estimates

To align the baseline wastewater prevalence estimates with the Coronavirus Infection Survey we used 0-intercept linear regression models on temporal partitions of the timeseries. A 0-intercept model (varying only the slope) is appropriate here given our expectation there are no SARS-CoV-2 genome copies in wastewater samples with no infected people in the sewershed. We upsampled the Coronavirus Infection Survey data using logarithmic interpolation between period midpoints to compare against wastewater data. Using the CoVariants dataset (Hodcroft, 2021) of the proportion of different sequenced SARS-CoV-2 variants through time for the United Kingdom, we defined time periods within which a particular variant type was dominant (at cutoffs of 25%, 50%, or 75% or more of sampled sequences); and used these time periods as the basis for regression. As an additional robustness test we evaluated a temporal regression model using a sliding 30-day window. To assess the agreement between wastewater and household survey derived estimates of infection prevalence we used the concordance correlation coefficient *r_c_* (Lin, 1989).

## Results

### Timeseries comparison of disease proxies in Scotland

In Figure 1 we compare several datasets that can serve as proxies for infection measured nationally in Scotland: the number of positive tests, test positivity, the 7-day nationally averaged wastewater, the number of daily hospital admissions and number of daily deaths. Qualitatively, the peaks and troughs of each these signals are temporally aligned; but the magnitude of peaks differs across signals - indicative of different biases with respect to understanding infection prevalence e.g., many more tests were performed in early 2022 than anytime in 2020; though testing rapidly declined after the end of restrictions and free mass testing from 1 April 2022 and the end of universal admissions testing in August 2022 (Pak et al., 2023; Whitaker et al., 2022). Additionally, the large percentages of test-positivity support the idea that tests were administered with a bias towards clinically symptomatic COVID-19 cases.

**Figure 1:**
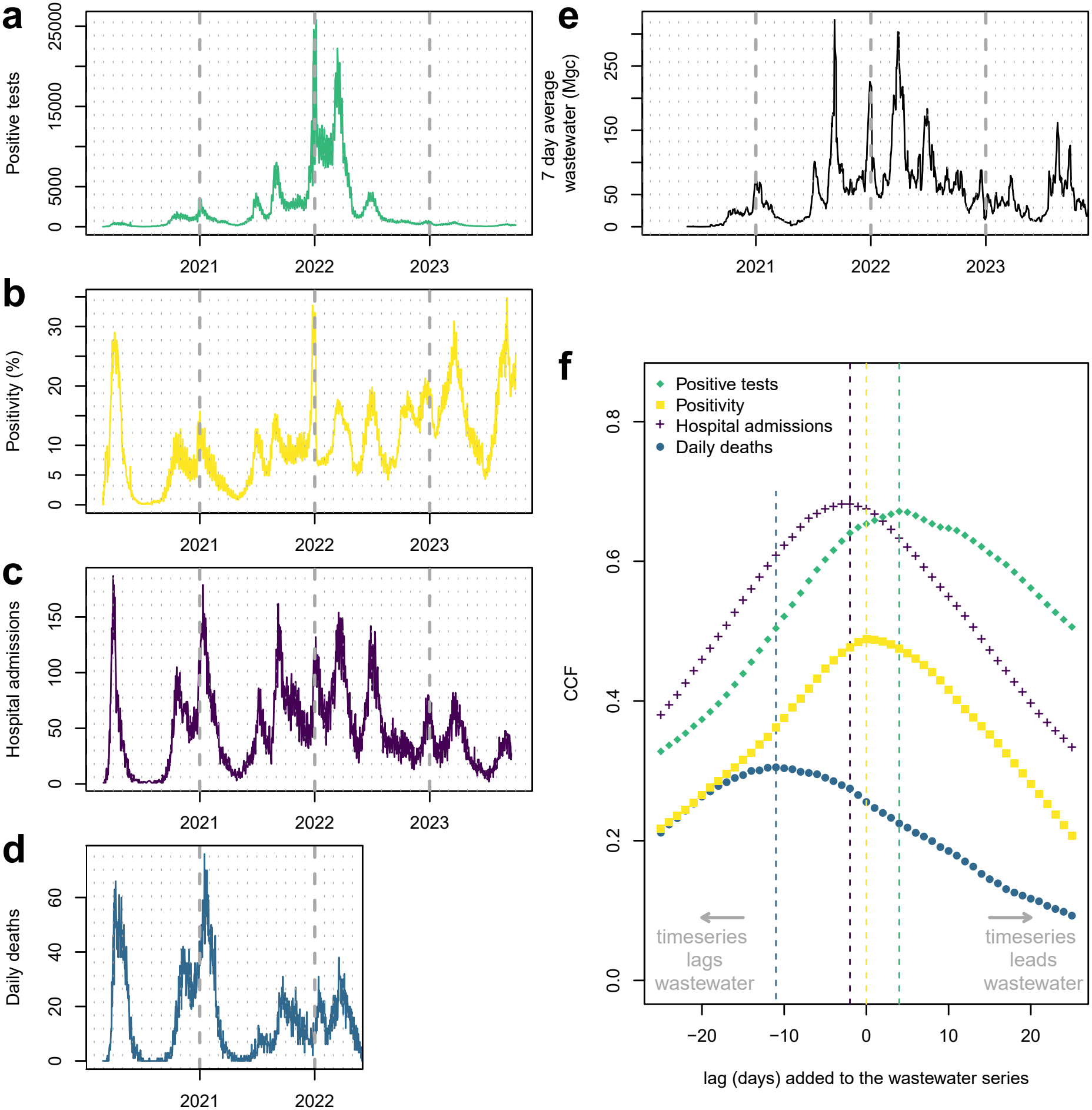
Comparison of COVID-19 disease proxies and their temporal correlations to wastewater in Scotland. Timeseries of total positive tests (a), test positivity (b), hospital admissions (c), daily deaths (d) and 7 day averaged wastewater (e) are shown. Note recording of daily deaths ended on 1 June 2022, hospitalizations on 17 September 2023, and tests on 1 October 2023. Thin vertical dotted lines denote the start of each month, with thick dashed lines denoting years. (f) cross-correlation analysis of each disease indicating timeseries compared against the 7-day averaged wastewater, where a negative lag is suggestive of wastewater being a leading indicator for the timeseries. Vertical dashed lines are drawn at the largest correlation, corresponding to 4 days (positive cases), 0 days (test positivity), -2 days (hospital admissions), -11 days (daily deaths). All analyses shown were statistically significant at the 95% level.

To quantitatively investigate temporal alignment of these indicators we used cross-correlation analysis, with a focus on assessing whether wastewater appeared to be a leading indicator of other clinical metrics. In Figure 1 we assess the Public Health Scotland (PHS) 7-day nationally averaged wastewater (with linear interpolation to fill in days without data) across the timeseries. We find that 7-day nationally averaged wastewater is a strong leading indicator of hospitalizations (r = 0.68, at 2 days), a leading indicator of daily deaths (r = 0.31, at 11 days), coincident with test-positivity (r = 0.49), and (contrary to expectations) a strong lagging indicator of positive cases (r = 0.67, at 4 days). To scrutinize this result further, in Figure S2 we show additional cross-correlation analysis using an additional wastewater timeseries using daily aggregated site measurements from the Scottish Environment Protection Agency (SEPA), breaking up test data by the testing source, and for robustness performing cross-correlations with and without data interpolation. We find that the PHS 7-day nationally averaged wastewater measurement is more strongly correlated than daily aggregated site measurements from the SEPA data; and that PHS is a lagging indicator of SEPA (r = 0.82 at 3 days with linear interpolated values; r = 0.8 at 1 day without data interpolation). While the combined cases timeseries is a leading indicator of wastewater measurements we found this result differed across testing types: with wastewater acting as a leading indicator for cases recorded via PCR testing (Pillar I), but a lagging indicator of antigen (Pillar II) and lateral flow device (LFD) testing. We found these results were mostly robust to the choice of interpolating data to fill gaps. Repeating this analysis onwards from 1 April 2022 following the end of free testing, in Figure S3, we instead find that wastewater is an incident or slight leading indicator of other disease timeseries. These enigmatic results potentially support the high-uptake of LFD testing when they became available at the beginning of 2022, but could also be suggestive of implementation challenges.

### A zero-shot wastewater model for COVID-19 prevalence estimates

We use a simple transformation to convert wastewater measures of SARS-CoV-2 genome copies into an estimate of disease prevalence by making a quasi-steady state assumption in that viral concentrations measured in wastewater should balance viral shedding into the sewer system by infected individuals in the sewershed (Equation 3). For PHS-derived wastewater prevalence estimates information on flow rates is integrated into the corresponding wastewater measurement (as Q in Equation 3), which is the only input quantity. For SEPA-derived wastewater prevalence estimates, we use a flow rate model (Equation 1) based on time of year and sewershed population, and use population-weighted aggregation of measurements to either subnational or national scales (Equation 4). These quantitative mechanistic models allow us to contrast wastewater derived estimates of infection prevalence against household derived estimates of infection prevalence via COVID-19 Infection Survey measurements. In Figure 2 we show this comparison both nationally, and aggregated to subnational regions used in the COVID-19 Infection Survey (Figure 2a). Subnational Community Infection Survey estimates are provided between 14 March 2021 and 28 February 2023. We see close concordance of these estimates both nationally and subnationally representing supporting evidence that both household-derived and wastewater-derived estimates can serve as reasonable proxies for infection prevalence. Despite this close concordance we note that these signals do not perfectly align: with wastewater estimates appearing larger than community survey estimates during mid-2021, and the reverse being true in 2023 and 2024. We posit that these temporal differences may be associated with changes in the underlying dominant SARS-CoV-2 viral variant.

**Figure 2:**
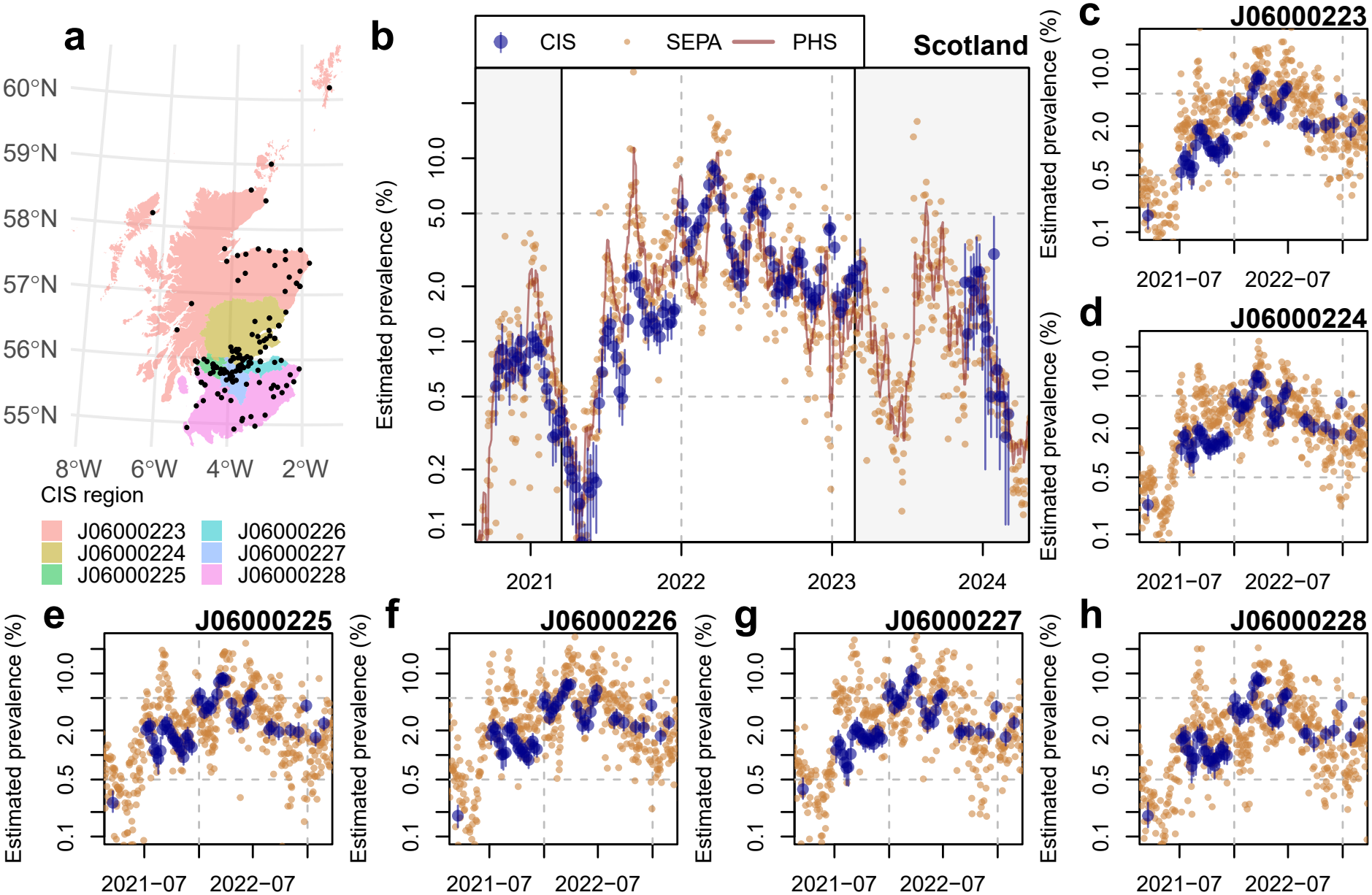
Assessing zero-shot wastewater model fits against household-derived estimates of disease prevalence. (a) Scotland wastewater sampling sites, and where they are located with respect to designated Covid-19 Infection Survey (CIS) subnational regions. Map produced from combining wastewater sampling site locations (Scorza et al., 2022) with Covid-19 infection survey regions (https://github.com/pouwelskb/shapefiles, last accessed 22 July 2026). Comparing community infection survey (CIS) estimates, and 95% credible intervals, of infection prevalence with estimates derived from zero-shot model with wastewater concentrations at (b) national and (c-g) subnational levels (note the logarithmic y-axis). CIS data is plotted at the midpoint of each sampling period. SEPA estimates are compiled and aggregated upwards from individual wastewater sites (using Equation 4), while PHS estimates are 7-day averaged national values (these values already integrate flow rate information and relate to using *Q*(*t*) in Equation 3). Subnational data (in outer panels) is only available between 14 March 2021 and 28 February 2023 which is delineated by shading in the national subplot (b).

### Variant-level analyses of wastewater prevalence estimates

To assess variant-level differences in wastewater prevalence estimates we utilized UK-level data on SARS-CoV-2 variant proportions (shown in Figure S4). We assigned percentile cutoffs (25,50,75%) to identify regions of time in which different variants were most prevalent and performed regression analysis (using an intercept of 0) to assess associations between wastewater and household estimates of COVID-19 prevalence. In these analyses, regression coefficients, *m*, below one indicate periods of time when the wastewater prevalence estimator needs reducing to match those of the community Covid-19 infection survey.

Overall, using all data we found slopes of 0.88 (0.84, 0.91), *R*^2^ = 0.79 using 7-day averaged PHS wastewater data and 0.65 (0.61, 0.68), *R*^2^ = 0.66 using nationally daily aggregated SEPA wastewater data. These slopes indicate that, on the whole, the assumptions contributing to Equation 3 and Equation 4 produce prevalence estimates that are slightly larger than those measured by the community infection survey. However, when we assess this relationship across different variant associated time periods we find variability in identified slope estimates. Figure 3 shows variant-level analysis using 7-day averaged PHS wastewater data at time periods each variant comprised 50% or more of total SARS-CoV-2 sampled genomes (a corresponding analysis with SEPA wastewater data is in Figure S5). This analysis supports lower slope coefficients associated with Alpha and Delta variants, indicative of increased fecal shedding during these periods; and larger slope coefficients associated with Omicron variants supporting reduced fecal shedding, consistent with (Prasek et al., 2023). Agglomerating analysis across all Omicron associated time periods we find regression slopes of 1.06 (1.02, 1.10), *R*^2^ = 0.88 using 7-day averaged PHS wastewater data and 0.79 (0.74, 0.83), *R*^2^ = 0.75 using nationally daily aggregated SEPA wastewater data.

**Figure 3:**
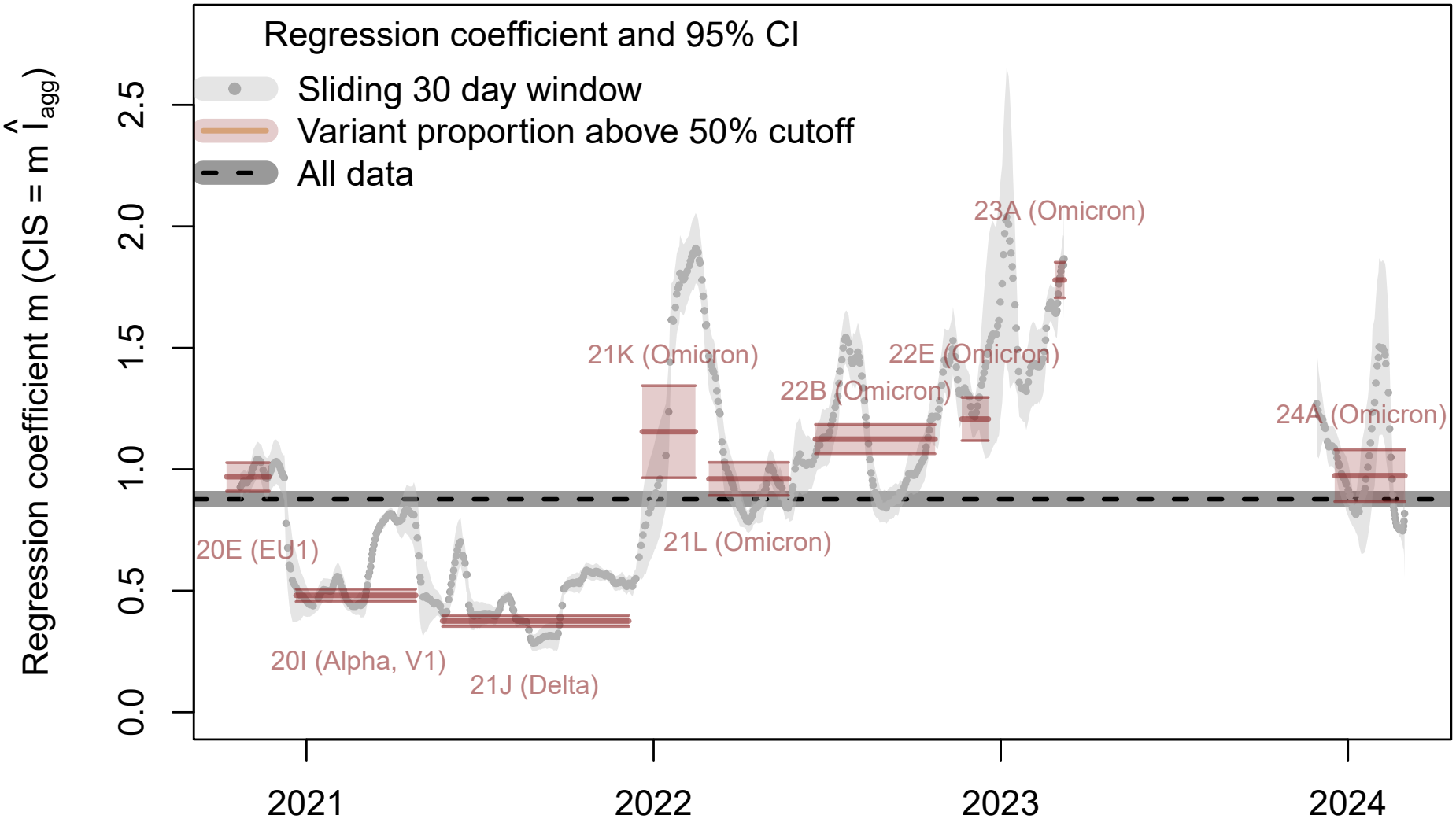
Underlying prominent SARS-CoV-2 variants help explain temporal changes in the relationship between disease prevalence estimates from wastewater and community surveys suggesting that viral fecal shedding was highest during Delta. Variant-level regressions between community infection survey (CIS) estimates of infection prevalence with those derived from PHS 7-day averaged national wastewater concentrations reveal differential associations. Red lines show 0-intercept regression slopes and 95% confidence intervals across periods of time when the denoted SARS-CoV-2 variant made up more than 50% of UK coronavirus samples. Grey points show 0-intercept regression slope and confidence intervals at the midpoint of a 30-day sliding window. Horizontal dashed lines show 0-intercept regression slope and confidence intervals across the whole dataset.

**Figure 4:**
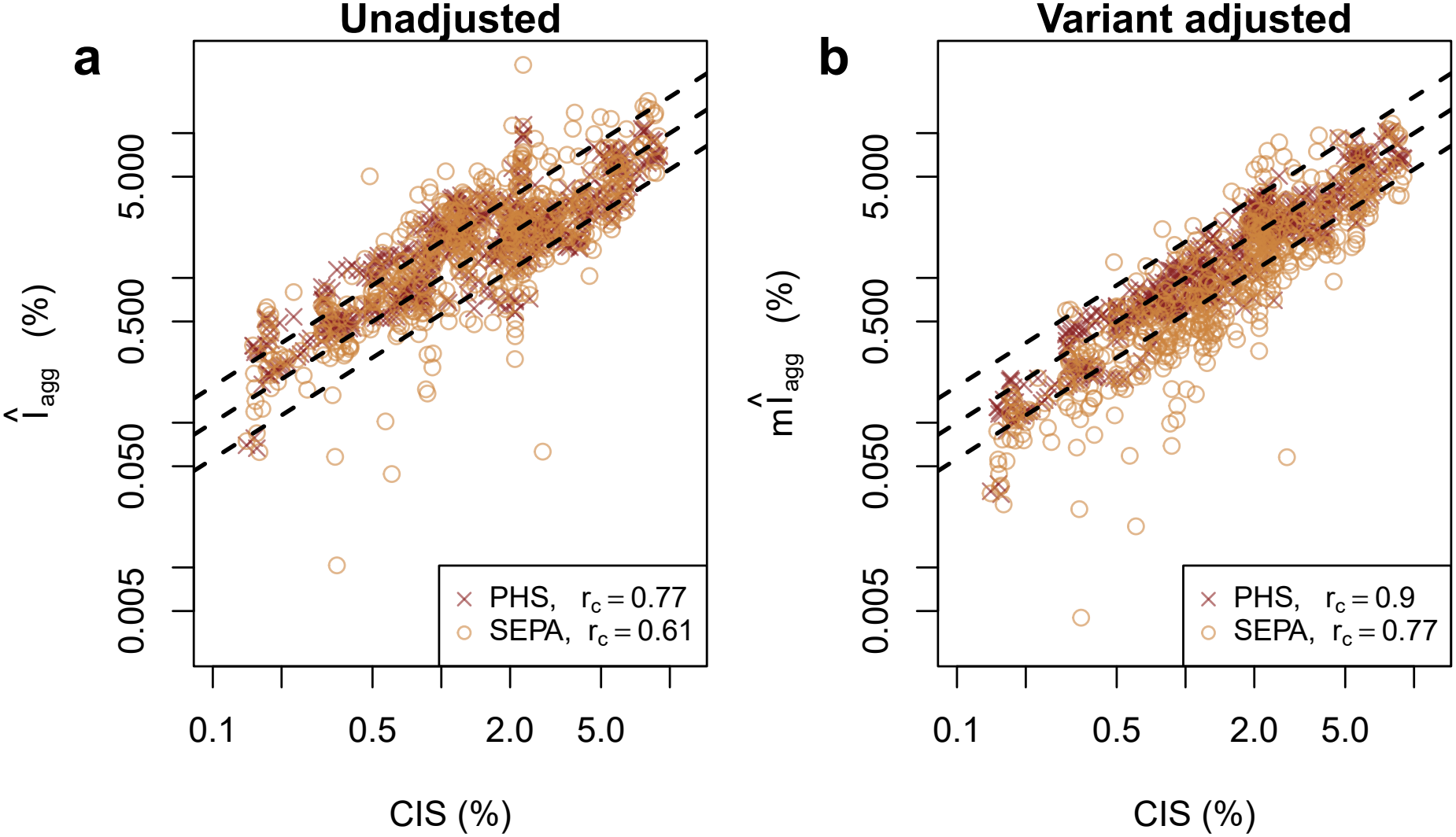
Accounting for variants improves wastewater model estimates of community infection survey. Here, we evaluate improvement in estimated infection prevalence by incorporating variant-level regressions. We compare logarithmically interpolated timeseries for the Community infection survey (CIS) and wastewater estimates of infection prevalence (a); and variant regression adjusted wastewater estimates of infection prevalence (b) derived from both national 7-day averages (PHS) and site-aggregated data (SEPA). The concordance correlation coefficient (*r_c_*) rounded to two decimal places is shown. For visualization, we choose to use a 50% variant cutoff as in Figure 3 and Figure S5; and only show data for timepoints which satisfy this cutoff. Dashed black lines represent *y* = *x* + 0.25, *y* = *x* (1:1 line), *y* = *x −* 0.25. Cumulative distributional summaries are shown in Figure S7.

As additional robustness checks of these findings, we repeated this analysis at additional variant cutoff levels and also on wastewater data aggregated to the geographic scales of the subnational Community Infection Survey datasets (see Figure 2a). Slope coefficient, 95% confidence intervals are graphically summarized in Figure S6; and with adjusted *R*^2^ values are reported for periods when a particular variant comprises more than 25%, 50% and 75% of total samples nationally in Table S1 and Table S2, with subnational analysis in Table S3-Table S8. We find only six of the described variants exceed the 75% cutoff threshold during the surveyed dates, with only five of these overlapping with the dates of the subnational Community Infection Surveys. Reducing to a 50% threshold allows analysis across 9 (6) variants nationally (subnationally); and further reducing to 25% threshold allows analysis across 10 (8) variants nationally (subnationally). Where evaluation was possible regression estimates appear largely robust against threshold cutoff choices. The largest differences from baseline (regression coefficient different than 1) appear during the Delta variant, with regression coefficient confidence intervals spanning 0.1 to 0.4 across the different regression analyses.

### Incorporating variant-level differences improves prevalence estimator alignment

To assess the impact of incorporating variant-level differences in how wastewater measurements translate to infectious prevalence, we utilize the regression coefficients and corresponding subset of data identified in the analyses shown in Figure 3 and Figure S5 at the 50% viral variant cutoff level.

Assessing agreement we find that the concordance correlation coefficient between CIS and PHS-derived prevalence estimates increases from *r_c_* = 0.77 (0.73, 0.80) without adjustments to *r_c_* = 0.9 (0.89, 0.92) when incorporating variant-specific regression coefficients. Between CIS and unadjusted SEPA-derived prevalence estimates we find *r_c_* = 0.61 (0.56, 0.65), which increases to *r_c_* = 0.77 (0.74, 0.80) when incorporating variant-specific regression coefficients. These differences in concordance are further visualized via cumulative distributions in Figure S7.

## Discussion

Wastewater based surveillance is an emerging complementary technology to existing infection surveillance efforts. Here, we show how wastewater measurements can be translated into estimates of infection prevalence that are largely concordant with independent large-scale household survey based estimates across a multi-year COVID-19 timeseries in Scotland at both national and subnational scales. Furthermore, we posit that changes in concordance between these independent estimates of infection prevalence are associated with changes in the underlying predominant viral variants and assess how this information could be incorporated to improve wastewater-based analyses. We used two complementary public sources of the same wastewater information in our analyses: PHS that incorporates flow rate information directly (we assume via the ammonia driven model of (Scorza et al., 2022)), but is only reported (as a 7-day average) at the national level; and SEPA that is at the wastewater site level, so can be aggregated upwards, but does not contain direct flow rate information.

Our regression based analysis suggests temporal differences between household- and wastewater-based infection prevalence estimates. While both timeseries should be treated as approximations of true infection prevalence, we believe the differences are structural, rather than just noise. Wastewater surveillance reached around 80% of Scotland’s population during the COVID-19 pandemic (Fang et al., 2022). Our interpretation, in concordance with Prasek et al., 2023, is that these differences correspond to differences in total viral shedding by infectious individuals over the course of the pandemic – rather than differences in flow rate, fecal production, or exogenous viral inputs into sewer systems e.g., we assume negligble inputs via wildlife (Holding et al., 2022). However, we are unable to differentiate whether differences in total viral shedding are due to a changing fraction of shedding individuals (*ϕ*), the per infected individual viral shedding rate (*δ*), or a combination thereof. These differences appear related to properties associated with specific viral variants (as indicated via our analyses); but could also be influenced by demographics and the changing immune landscape – from both vaccinations (70% of the population reached fully vaccinated status by November 2021) and prior infections. We also note that the relationship between multiple disease indicator timeseries is non-stationary over pandemic periods which may have multiple underlying causes such as emergent transmission dynamics, policy-making directives, as well as availability and emergence of new tests, treatments and vaccines e.g., (Mao et al., 2026; Schill et al., 2023).

A large challenge in conducting this analysis were the competing temporal and spatial scales in recorded data; and considering frameworks that allow for easier integration across multiple types of datasets should be a consideration of epidemic preparedness teams. In particular, we note the viral variant data we utilized was for the United Kingdom as a whole, rather than specific to Scotland; and that the cutoffs we developed for assessing time periods of predominant variants are crude; lower cutoff values result in an increase in the amount of data to inform each regression, but also lower the relative predominance of a particular viral variant. Future work may consider incorporating differential effects for multiple viral variants directly.

As we have shown, wastewater-based surveillance can provide data representative of community disease prevalence that is not biased by individual symptomaticity or ability to access clinical testing; and also can function as a strongly correlated leading indicator of hospitalizations (Figure 1, and also via wastewater sampled genetic diversity see Hill et al., 2026). In doing so, it may provide data with reduced socioeconomic biases, relative to other disease proxies, which may help promote more equitable public health responses across populations (Maree et al., 2025; Reckling et al., 2026) - with the caveat that not all populations are connected to sewersheds: 10% of Scottish households, and 20% of households in the United States are not (Lawson & Davies, 2025; Yu et al., 2024). Additionally, we note the duration of the wastewater surveillance program in Scotland surpassed the duration at which other clinical information was publicly recorded, including beyond the period of free universal testing which may have led to bias in testing proxies (Pak et al., 2023, and see Figure 1). Understanding the biases associated with data channels is invaluable to epidemic modeling efforts in which transmission is typically constrained by uncertain disease proxies – which are influenced by reporting bias and delay, and for which behavioral feedback can modify transmission dynamics (Harris et al., 2026).

Beyond assessing viral genome copies, and diversity (Hill et al., 2026), other epidemiologically relevant signals may be present in wastewater, including human antibodies such as secretory IgA, which could be helpful in additionally assessing population-levels of immunity (Stephenson et al., 2024). Combining clinical and wastewater sequencing has been shown to help reveal geographic spread of transmission e.g., for measles (Gwala et al., 2026). Additionally, deep untargeted sequencing approaches have the potential to provide meaningful disease surveillance across a wide suite of pathogens (Justen et al., 2026). As efforts to categorize and measure community viral transmission via wastewater continue to grow and improve – so too must efforts to integrate these types of data within epidemiological modeling frameworks, and public health risk-assessment and decision-making processes. Public surveys appear to show that populations value and are broadly supportive of wastewater surveillance and its use in interpreting the resulting data to determine whether they should engage in protective behaviors (Soelaeman et al., 2024; Yoo et al., 2025). An important aspect of future research therefore should be in considering ways to effectively communicate wastewater derived information – and understand how the public may value such information in their own decision-making processes (Jenkins et al., 2024). Such efforts will be critical to providing localized real-time information to face future pandemics (Gostin, 2022; Sinclair et al., 2023), especially given confusion among the public for commonplace epidemiological metrics (Vromans et al., 2024), and privacy concerns regarding wastewater derived information (Boger & Ozer, 2023; Ren et al., 2024). Such a future, in which wastewater surveillance is part of an always-on approach to pandemic preparedness (van der Westhuizen et al., 2024), is dependent on governments recognizing the strengths of these approaches and committing to financially supporting and sustaining the infrastructure, coordination, and technical expertise required to monitor and respond to future outbreaks.

## Conclusion

Wastewater is a promising form of ‘always-on’ disease surveillance for COVID-19 and beyond. Here, we have shown that these approaches can benefit from opportunities for calibration with household survey estimates, especially in light of the emergence of contemporary viral variants. Our work supports an integrated approach to community disease surveillance that incorporates wastewater monitoring, household surveys, and next-generation sequencing to assess infection prevalence, inform response, and provide localized, real-time epidemiological risk estimates.

## Acknowledgments

We thank Jonathan Dushoff for constructive feedback during manuscript preparation, and Akash Arani for code review. This work was supported by funds from the Centers for Disease Control and Prevention awarded to J.S.W. and S.J.B. (award number 75D30122C15294). S.J.B. acknowledges support from the University of Maryland Grand Challenges project: Resilient Engagement for Action and Disaster Initiative for Public Health Emergencies, formerly the Pandemic Readiness Initiative.

J.S.W acknowledges support from Simons Foundation grant MPS-SIP-00930382. S.J.B. and J.S.W. are investigators at the University of Maryland-Institute for Health Computing, which is supported by funding from Montgomery County, Maryland and The University of Maryland Strategic Partnership: MPowering the State, a formal collaboration between the University of Maryland, College Park and the University of Maryland, Baltimore.

## Data availability statement

All data used in this manuscript is publicly accessible, as described in the Methods section. Code for all analyses and figures is available at https://github.com/sjbeckett/WBECOVID19variants and archived on Zenodo (Beckett et al., 2026).

---

**Figure S1:**
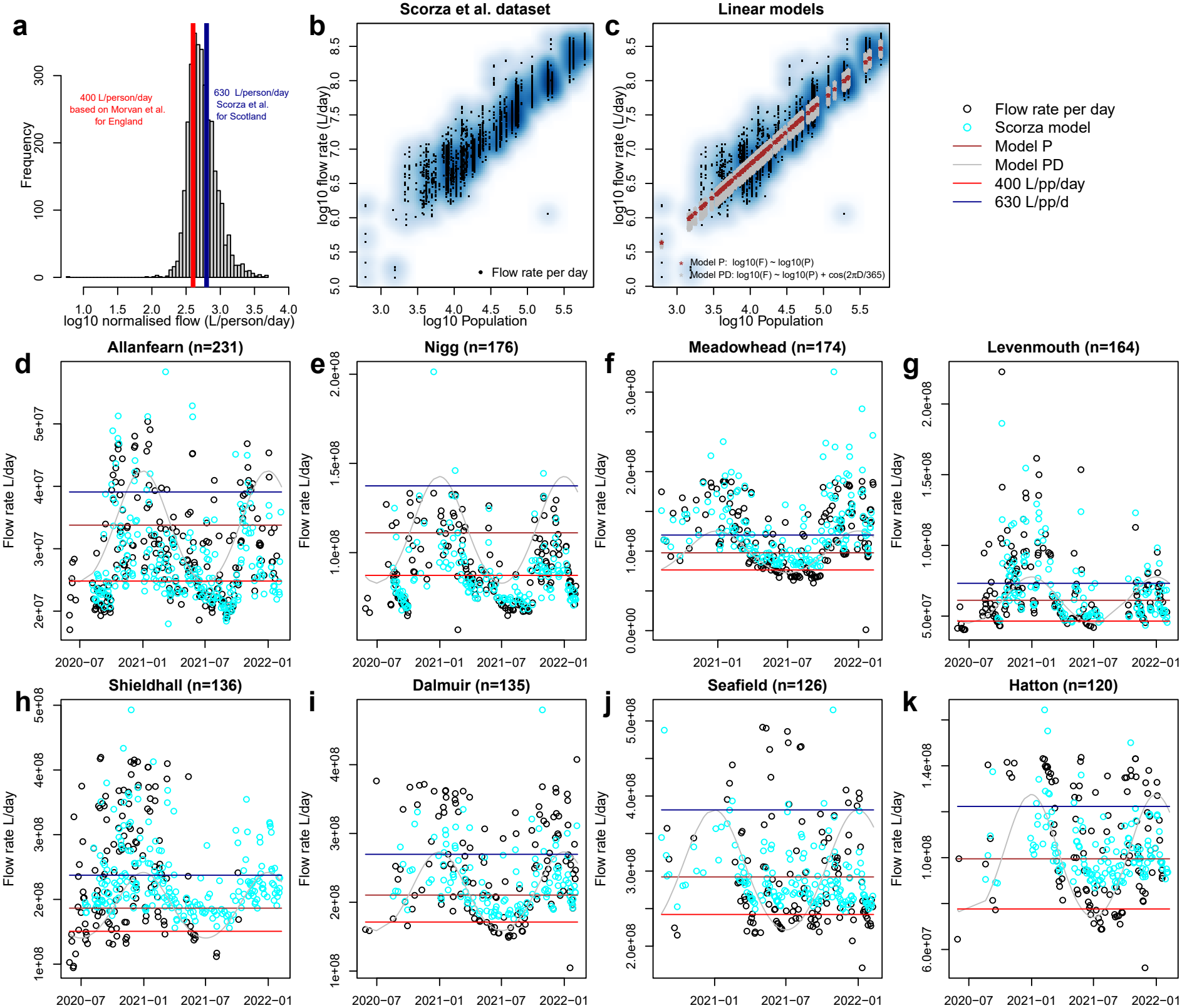
Flow rate analysis: A) histogram of 3235 population normalized flow rates from 91 wastewater sites as recorded in Scorza et al., 2022 from May 2020 to February 2022. Vertical lines denote normalized flow rate assumed for England in Morvan et al., 2022 (red) and the average of the Scottish data (Scorza et al., 2022) (blue). B) Comparing flow rate against population size. C) Overlaying two linear models on the raw data: model P is: log_10_(*F* ) *∼* log_10_(*P*), model PD includes a periodic component as: log_10_(*F*) *∼* log_10_(*P*) +cos (2*πD/*365). D-K) Comparisons of data and models at example individual wastewater sites (n is the number of flow rate datapoints). The Scorza model (cyan points, only shown in D-K) is a statistical model described in Scorza et al., 2022 that additionally utilizes collated ammonia data (this data is not published alongside the PHS or SEPA wastewater data).

**Figure S2:**
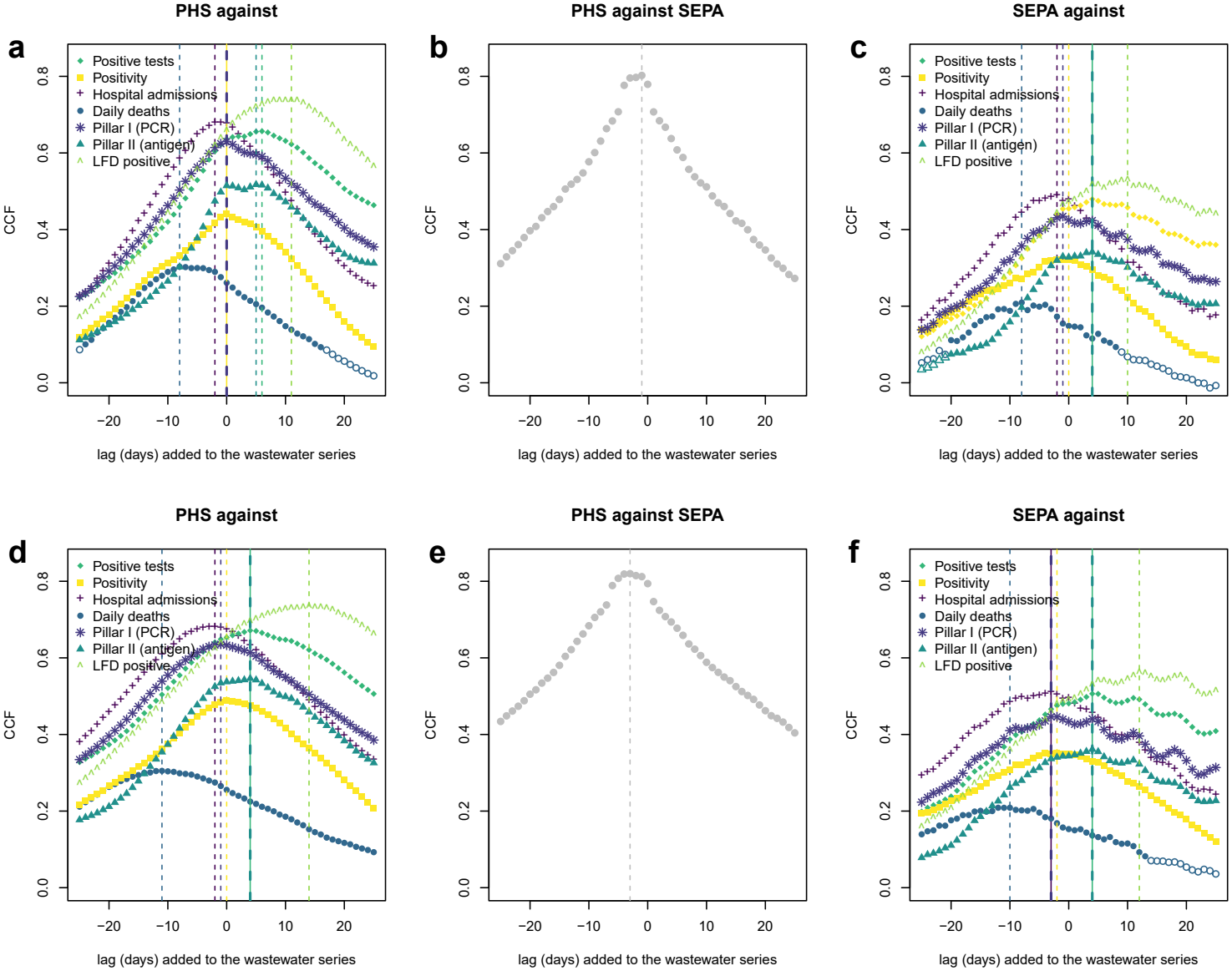
Cross-correlation analysis: top-row shows analysis preserving missing data in wastewater timeseries; bottom-row uses linear interpolation to fill timeseries gaps. Vertical lines show the lag with the largest correlation value for each cross-correlation series. Open symbols denote correlations which were not statistically significant at the 95% level.

**Figure S3:**
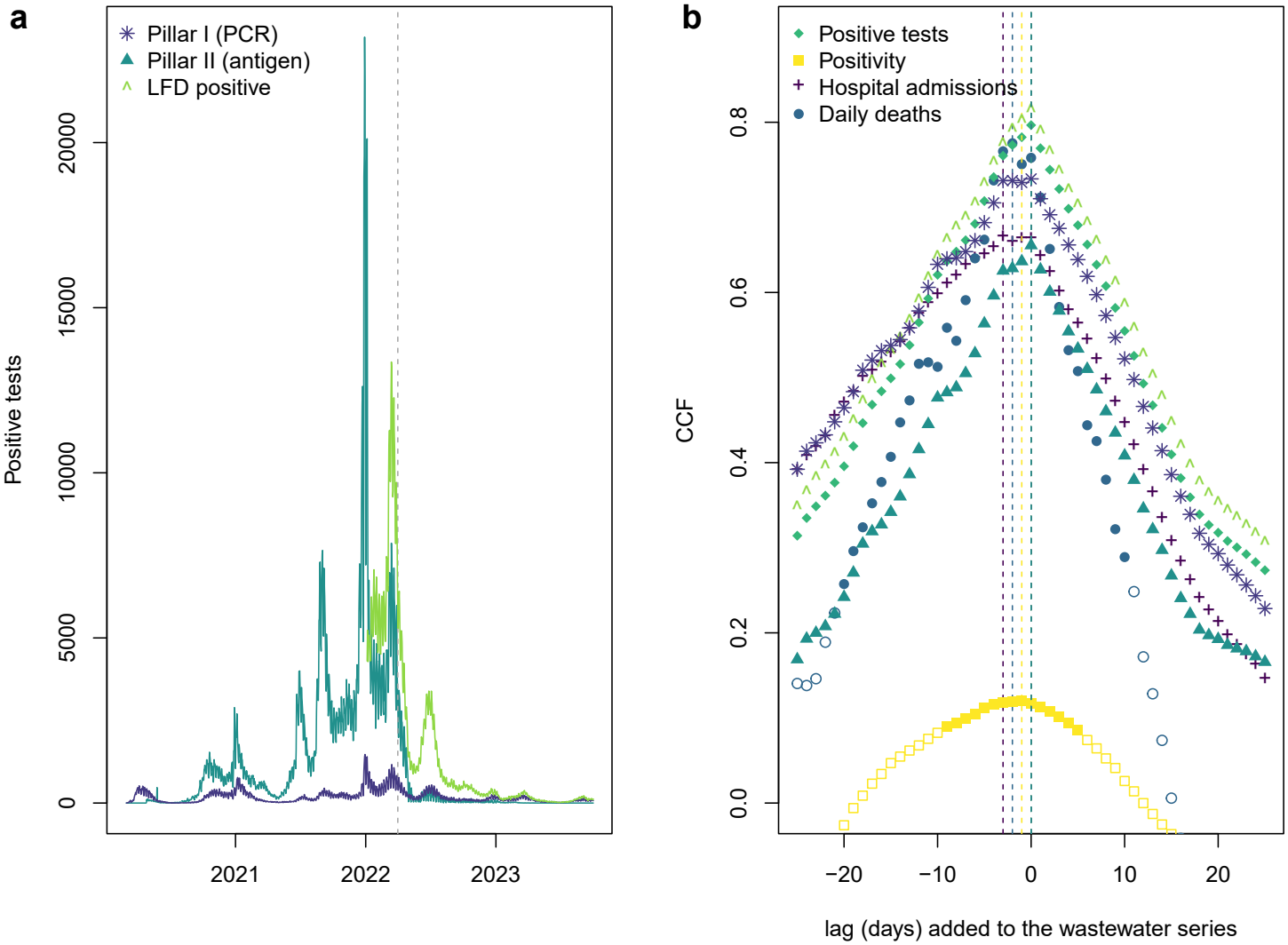
A) positive tests classified by testing type. Vertical dashed line denotes end of free testing (1st April 2022). B) Cross-correlation analysis applied after the end of free testing. Open symbols denote correlations which were not statistically significant at the 95% level.

**Figure S4:**
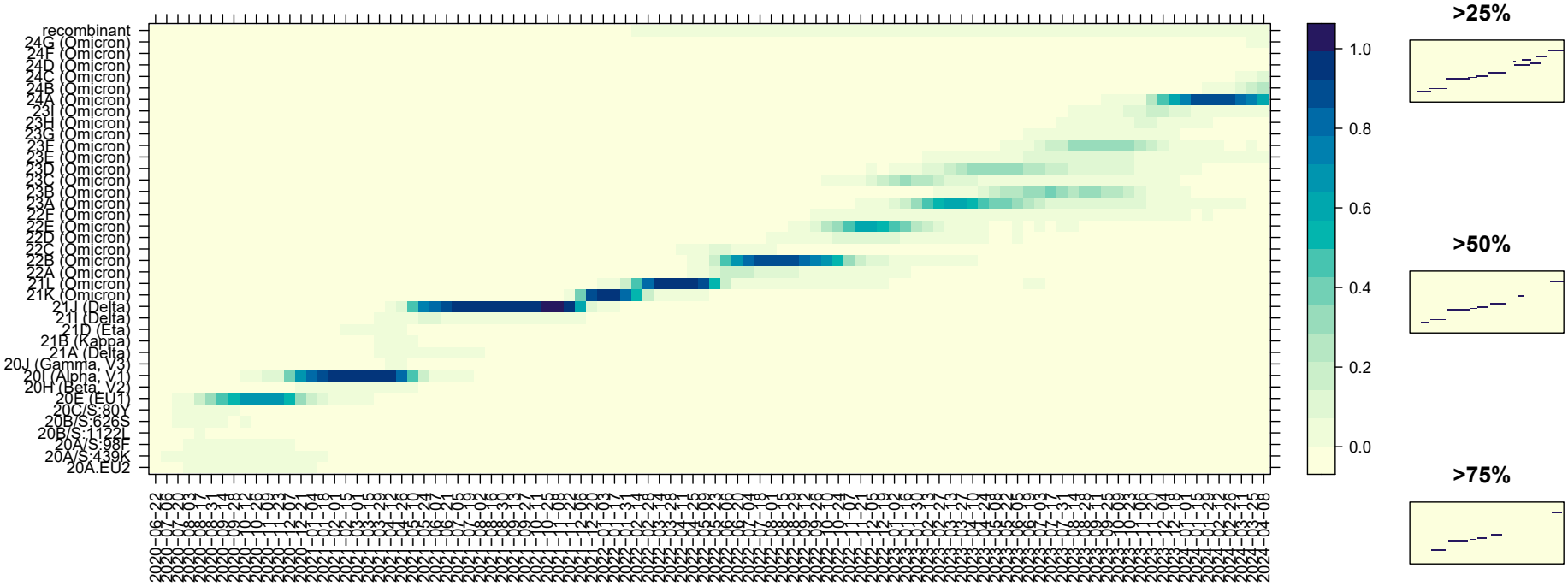
Composition of sequenced SARS-CoV-2 variants through time in the United Kingdom (2020-06-22 - 2024-04-08). Right hand panels show presence/absence of particular variants reaching a particular cutoff of the proportion of total sample sequences in each time period.

**Figure S5:**
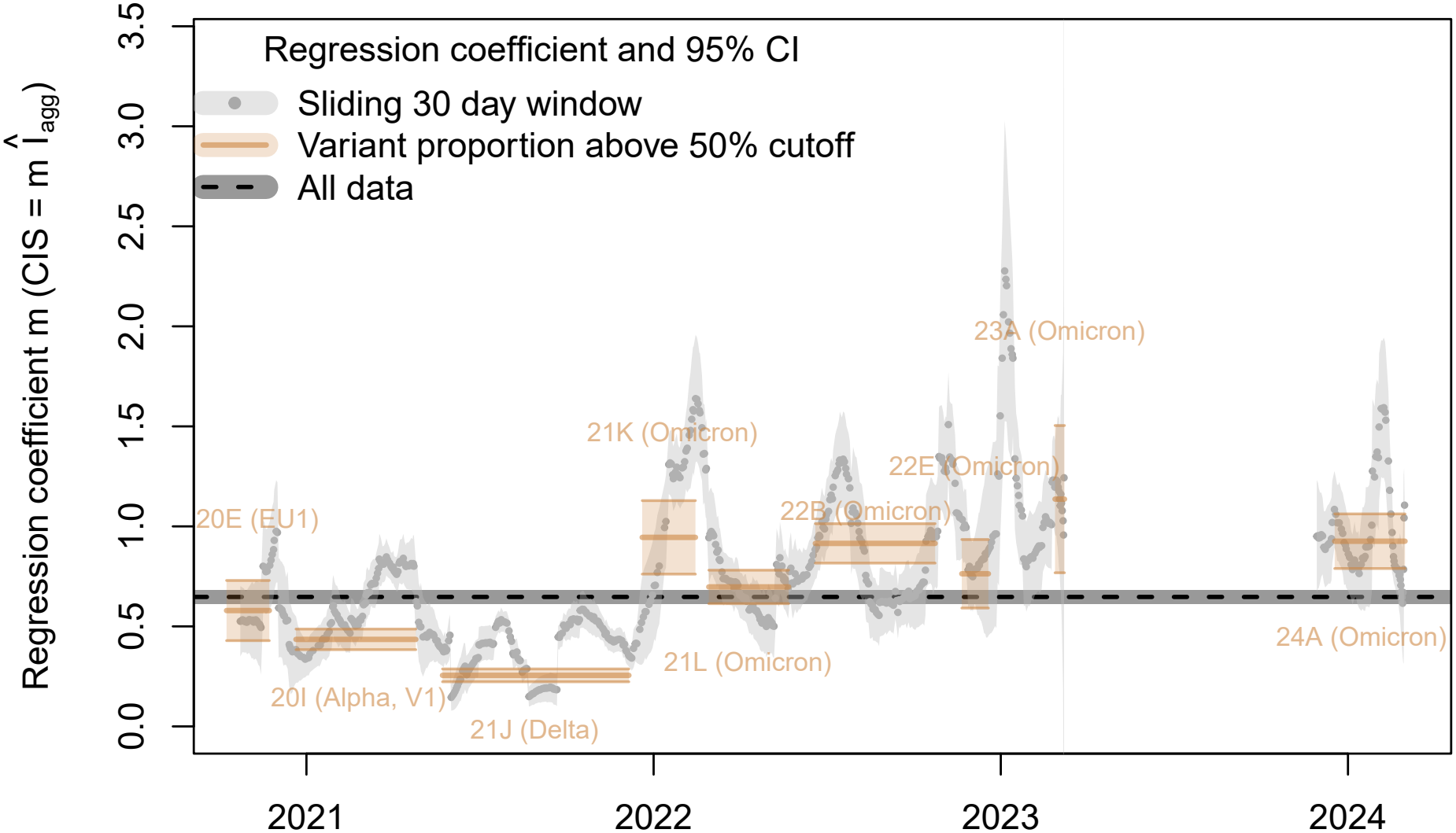
Underlying prominent SARS-CoV-2 variants help explain temporal changes in the relationship between disease prevalence estimates from wastewater and community surveys suggesting that viral fecal shedding was highest during Delta. Variant-level regressions between community infection survey (CIS) estimates of infection prevalence with those derived from nationally aggregated SEPA wastewater concentrations reveal differential associations. Red lines show 0-intercept regression slopes and 95% confidence intervals across periods of time when the denoted SARS-CoV-2 variant made up more than 50% of UK coronavirus samples. Grey points show 0-intercept regression slope and confidence intervals at the midpoint of a 30-day sliding window. Horizontal dashed lines show 0-intercept regression slope and confidence intervals across the whole dataset.

**Figure S6:**
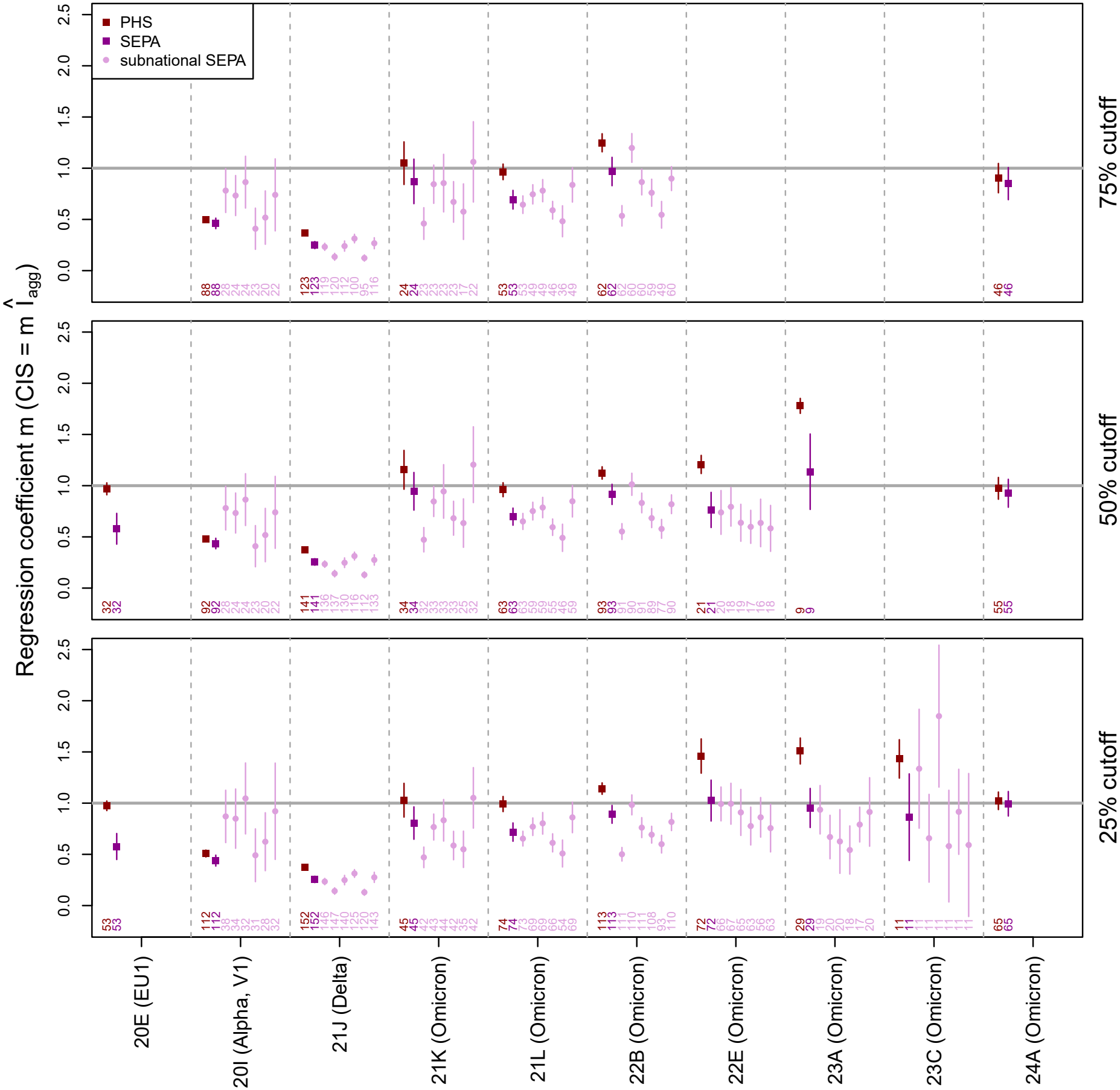
Estimated zero-intercept regression coefficients (m) and 95% confidence intervals associated with different variants across 25% (bottom), 50% (middle), and 75% (top) levels of variant cutoffs. Zero-intercept regressions are assessed between national Coronavirus (COVID-19) Infection Survey (CIS) and wastewater (WW) (denoted by squares); or subnational CIS and wastewater (circles). The subnational points correspond,in order, to J06000223 through J06000228. Inset numbers correspond to the number of datapoints used in each assessed regression. Coefficients and adjusted R-squared values are provided in Supplementary Tables S1-S8. Examples of these variant-level regressions for the national level for 50% (see middle panel) are shown for PHS in Figure 3 and SEPA in Figure S5.

**Figure S7:**
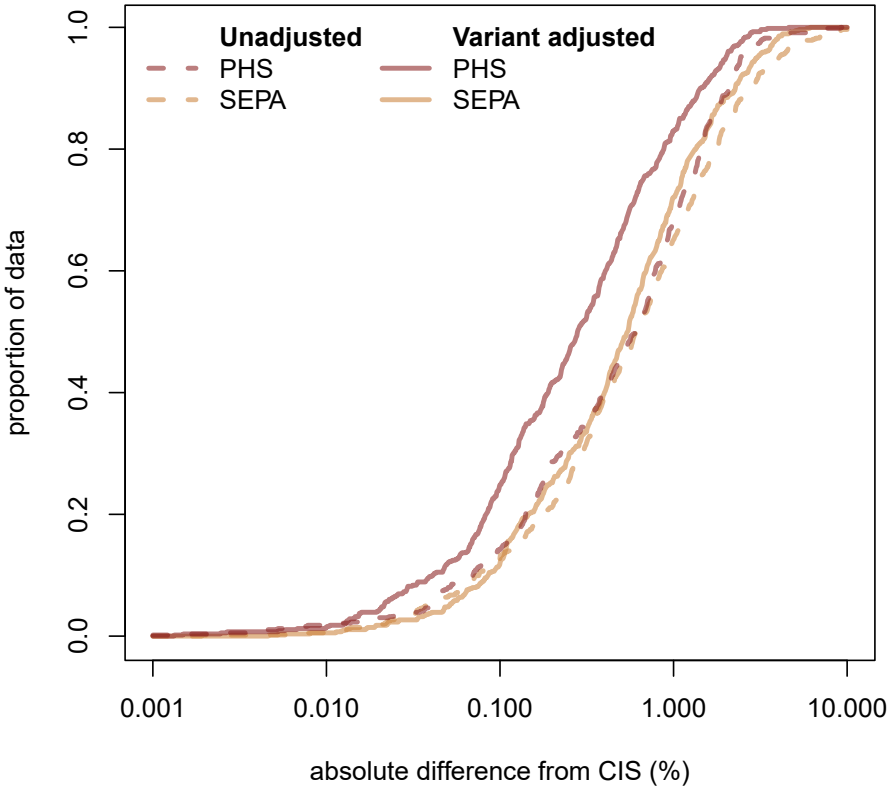
Assessing inclusion of variant-level regression coefficients. The subset of data plotted in Figure 4 are replotted in terms of the proportion of data (y-axis) that is less than a threshold absolute difference (x-axis) between estimated wastewater prevalence (PHS or SEPA) and the community Infection survey (CIS). For example, over 30% of variant adjusted PHS-derived estimates of infectious prevalence are less than 0.1% different to CIS values.

**Table S1:** Comparison of regression slope coefficients and 95% confidence intervals (CI) and associated adjusted *R*^2^ identified between COVID-19 infection survey data and estimated wastewater prevalence (via PHS national 7 day averaged wastewater) over different time periods corresponding to when a SARS-CoV-2 variant is above a cutoff threshold of total sampled SARS-Cov-2 genomes. NA indicates that the specified variant was not greater than the set threshold. All values reported to 2 decimal points

|  | 25% cutoff |  | 50% cutoff |  | 75% cutoff |  |
| Variant | Slope (CI) | *R*<sup>2</sup> | Slope (CI) | *R*<sup>2</sup> | Slope (CI) | *R*<sup>2</sup> |
|---|---|---|---|---|---|---|
| 20E (EU1) | 0.97 (0.93, 1.02) | 0.97 | 0.97 (0.91, 1.03) | 0.97 | NA | NA |
| 20I (Alpha, V1) | 0.51 (0.47, 0.54) | 0.89 | 0.48 (0.46, 0.51) | 0.94 | 0.50 (0.47, 0.52) | 0.94 |
| 21J (Delta) | 0.38 (0.35, 0.40) | 0.88 | 0.38 (0.35, 0.40) | 0.88 | 0.37 (0.35, 0.39) | 0.88 |
| 21K (Omicron) | 1.03 (0.86, 1.19) | 0.78 | 1.15 (0.97, 1.34) | 0.82 | 1.05 (0.84, 1.26) | 0.83 |
| 21L (Omicron) | 0.99 (0.92, 1.07) | 0.91 | 0.96 (0.89, 1.03) | 0.93 | 0.96 (0.89, 1.04) | 0.93 |
| 22B (Omicron) | 1.14 (1.09, 1.20) | 0.94 | 1.12 (1.06, 1.18) | 0.94 | 1.25 (1.16, 1.34) | 0.93 |
| 22E (Omicron) | 1.46 (1.29, 1.63) | 0.81 | 1.21 (1.12, 1.30) | 0.97 | NA | NA |
| 23A (Omicron) | 1.51 (1.38, 1.64) | 0.95 | 1.78 (1.71, 1.85) | 1.00 | NA | NA |
| 23C (Omicron) | 1.43 (1.24, 1.62) | 0.96 | NA | NA | NA | NA |
| 24A (Omicron) | 1.02 (0.94, 1.11) | 0.90 | 0.97 (0.87, 1.08) | 0.86 | 0.90 (0.76, 1.05) | 0.78 |

**Table S2:** Comparison of regression slope coefficients and 95% confidence intervals (CI) and associated adjusted *R*^2^ identified between COVID-19 infection survey data and estimated wastewater prevalence (via nationally aggregated SEPA wastewater data) over different time periods corresponding to when a SARS-CoV-2 variant is above a cutoff threshold of total sampled SARS-Cov-2 genomes. NA indicates that the specified variant was not greater than the set threshold. All values reported to 2 decimal points

|  | 25% cutoff |  | 50% cutoff |  | 75% cutoff |  |
| Variant | Slope (CI) | *R*<sup>2</sup> | Slope (CI) | *R*<sup>2</sup> | Slope (CI) | *R*<sup>2</sup> |
|---|---|---|---|---|---|---|
| 20E (EU1) | 0.58 (0.45, 0.70) | 0.61 | 0.58 (0.43, 0.73) | 0.65 | NA | NA |
| 20I (Alpha, V1) | 0.44 (0.39, 0.49) | 0.70 | 0.44 (0.38, 0.49) | 0.75 | 0.46 (0.41, 0.51) | 0.78 |
| 21J (Delta) | 0.26 (0.22, 0.29) | 0.64 | 0.26 (0.22, 0.29) | 0.64 | 0.25 (0.21, 0.28) | 0.62 |
| 21K (Omicron) | 0.81 (0.65, 0.96) | 0.70 | 0.95 (0.76, 1.13) | 0.76 | 0.87 (0.65, 1.09) | 0.74 |
| 21L (Omicron) | 0.72 (0.63, 0.81) | 0.77 | 0.70 (0.61, 0.78) | 0.81 | 0.69 (0.60, 0.78) | 0.81 |
| 22B (Omicron) | 0.89 (0.80, 0.98) | 0.78 | 0.91 (0.82, 1.01) | 0.78 | 0.97 (0.83, 1.11) | 0.76 |
| 22E (Omicron) | 1.02 (0.83, 1.22) | 0.59 | 0.76 (0.59, 0.93) | 0.80 | NA | NA |
| 23A (Omicron) | 0.95 (0.76, 1.14) | 0.78 | 1.14 (0.77, 1.50) | 0.85 | NA | NA |
| 23C (Omicron) | 0.86 (0.44, 1.29) | 0.64 | NA | NA | NA | NA |
| 24A (Omicron) | 0.99 (0.87, 1.11) | 0.81 | 0.93 (0.79, 1.06) | 0.77 | 0.85 (0.69, 1.01) | 0.72 |

**Table S3:** Comparison of regression slope coefficients and 95% confidence intervals (CI) and associated adjusted *R*^2^ identified between COVID-19 infection survey data and estimated wastewater prevalence (via aggregated SEPA wastewater data to J06000223) over different time periods corresponding to when a SARS-CoV-2 variant is above a cutoff threshold of total sampled SARS-Cov-2 genomes. NA indicates that the specified variant was not greater than the set threshold. All values reported to 2 decimal points

|  | 25% cutoff |  | 50% cutoff |  | 75% cutoff |  |
| Variant | Slope (CI) | *R*<sup>2</sup> | Slope (CI) | *R*<sup>2</sup> | Slope (CI) | *R*<sup>2</sup> |
|---|---|---|---|---|---|---|
| 20I (Alpha, V1) | 0.87 (0.61, 1.13) | 0.55 | 0.78 (0.57, 1.00) | 0.66 | 0.78 (0.57, 1.00) | 0.66 |
| 21J (Delta) | 0.23 (0.20, 0.26) | 0.61 | 0.23 (0.20, 0.27) | 0.61 | 0.23 (0.20, 0.27) | 0.60 |
| 21K (Omicron) | 0.47 (0.37, 0.57) | 0.68 | 0.47 (0.35, 0.59) | 0.67 | 0.46 (0.30, 0.61) | 0.62 |
| 21L (Omicron) | 0.65 (0.58, 0.73) | 0.82 | 0.65 (0.57, 0.73) | 0.81 | 0.64 (0.56, 0.73) | 0.81 |
| 22B (Omicron) | 0.50 (0.43, 0.57) | 0.67 | 0.55 (0.48, 0.63) | 0.69 | 0.54 (0.44, 0.63) | 0.65 |
| 22E (Omicron) | 0.99 (0.83, 1.16) | 0.68 | 0.74 (0.52, 0.95) | 0.72 | NA | NA |
| 23A (Omicron) | 0.94 (0.70, 1.17) | 0.78 | NA | NA | NA | NA |
| 23C (Omicron) | 1.34 (0.76, 1.92) | 0.70 | NA | NA | NA | NA |

**Table S4:**
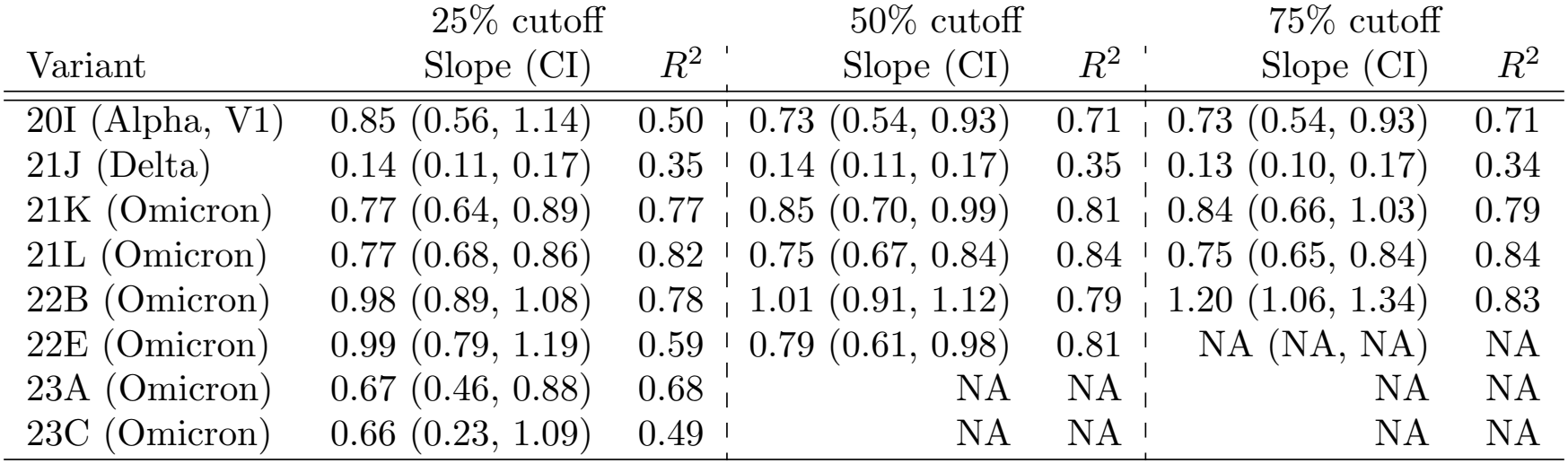
Comparison of regression slope coefficients and 95% confidence intervals (CI) and associated adjusted *R*^2^ identified between COVID-19 infection survey data and estimated wastewater prevalence (via aggregated SEPA wastewater data to J06000224) over different time periods corresponding to when a SARS-CoV-2 variant is above a cutoff threshold of total sampled SARS-Cov-2 genomes. NA indicates that the specified variant was not greater than the set threshold. All values reported to 2 decimal points

|  | 25% cutoff |  | 50% cutoff |  | 75% cutoff |  |
| Variant | Slope (CI) | *R*<sup>2</sup> | Slope (CI) | *R*<sup>2</sup> | Slope (CI) | *R*<sup>2</sup> |
|---|---|---|---|---|---|---|
| 20I (Alpha, V1) | 0.85 (0.56, 1.14) | 0.50 | 0.73 (0.54, 0.93) | 0.71 | 0.73 (0.54, 0.93) | 0.71 |
| 21J (Delta) | 0.14 (0.11, 0.17) | 0.35 | 0.14 (0.11, 0.17) | 0.35 | 0.13 (0.10, 0.17) | 0.34 |
| 21K (Omicron) | 0.77 (0.64, 0.89) | 0.77 | 0.85 (0.70, 0.99) | 0.81 | 0.84 (0.66, 1.03) | 0.79 |
| 21L (Omicron) | 0.77 (0.68, 0.86) | 0.82 | 0.75 (0.67, 0.84) | 0.84 | 0.75 (0.65, 0.84) | 0.84 |
| 22B (Omicron) | 0.98 (0.89, 1.08) | 0.78 | 1.01 (0.91, 1.12) | 0.79 | 1.20 (1.06, 1.34) | 0.83 |
| 22E (Omicron) | 0.99 (0.79, 1.19) | 0.59 | 0.79 (0.61, 0.98) | 0.81 | NA (NA, NA) | NA |
| 23A (Omicron) | 0.67 (0.46, 0.88) | 0.68 | NA | NA | NA | NA |
| 23C (Omicron) | 0.66 (0.23, 1.09) | 0.49 | NA | NA | NA | NA |

**Table S5:** Comparison of regression slope coefficients and 95% confidence intervals (CI) and associated adjusted *R*^2^ identified between COVID-19 infection survey data and estimated wastewater prevalence (via aggregated SEPA wastewater data to J06000225) over different time periods corresponding to when a SARS-CoV-2 variant is above a cutoff threshold of total sampled SARS-Cov-2 genomes. NA indicates that the specified variant was not greater than the set threshold. All values reported to 2 decimal points

|  | 25% cutoff |  | 50% cutoff |  | 75% cutoff |  |
| Variant | Slope (CI) | *R*<sup>2</sup> | Slope (CI) | *R*<sup>2</sup> | Slope (CI) | *R*<sup>2</sup> |
|---|---|---|---|---|---|---|
| 20I (Alpha, V1) | 1.05 (0.70, 1.39) | 0.54 | 0.86 (0.61, 1.12) | 0.67 | 0.86 (0.61, 1.12) | 0.67 |
| 21J (Delta) | 0.25 (0.20, 0.29) | 0.45 | 0.25 (0.20, 0.29) | 0.45 | 0.24 (0.19, 0.29) | 0.45 |
| 21K (Omicron) | 0.83 (0.63, 1.04) | 0.61 | 0.94 (0.68, 1.21) | 0.62 | 0.85 (0.57, 1.14) | 0.63 |
| 21L (Omicron) | 0.80 (0.70, 0.91) | 0.77 | 0.79 (0.69, 0.89) | 0.81 | 0.78 (0.67, 0.89) | 0.81 |
| 22B (Omicron) | 0.76 (0.66, 0.86) | 0.68 | 0.83 (0.74, 0.93) | 0.76 | 0.86 (0.74, 0.99) | 0.76 |
| 22E (Omicron) | 0.91 (0.68, 1.13) | 0.50 | 0.64 (0.46, 0.82) | 0.74 | NA | NA |
| 23A (Omicron) | 0.63 (0.31, 0.94) | 0.46 | NA | NA | NA | NA |
| 23C (Omicron) | 1.85 (1.16, 2.54) | 0.76 | NA | NA | NA | NA |

**Table S6:** Comparison of regression slope coefficients and 95% confidence intervals (CI) and associated adjusted *R*^2^ identified between COVID-19 infection survey data and estimated wastewater prevalence (via aggregated SEPA wastewater data to J06000226) over different time periods corresponding to when a SARS-CoV-2 variant is above a cutoff threshold of total sampled SARS-Cov-2 genomes. NA indicates that the specified variant was not greater than the set threshold. All values reported to 2 decimal points

|  | 25% cutoff |  | 50% cutoff |  | 75% cutoff |  |
| Variant | Slope (CI) | *R*<sup>2</sup> | Slope (CI) | *R*<sup>2</sup> | Slope (CI) | *R*<sup>2</sup> |
|---|---|---|---|---|---|---|
| 20I (Alpha, V1) | 0.49 (0.23, 0.75) | 0.31 | 0.41 (0.21, 0.61) | 0.42 | 0.41 (0.21, 0.61) | 0.42 |
| 21J (Delta) | 0.31 (0.28, 0.35) | 0.68 | 0.31 (0.27, 0.35) | 0.69 | 0.31 (0.27, 0.35) | 0.69 |
| 21K (Omicron) | 0.59 (0.45, 0.72) | 0.63 | 0.68 (0.52, 0.85) | 0.68 | 0.67 (0.47, 0.87) | 0.68 |
| 21L (Omicron) | 0.61 (0.52, 0.70) | 0.74 | 0.59 (0.51, 0.67) | 0.80 | 0.59 (0.50, 0.68) | 0.80 |
| 22B (Omicron) | 0.69 (0.61, 0.77) | 0.72 | 0.68 (0.59, 0.78) | 0.71 | 0.76 (0.63, 0.89) | 0.69 |
| 22E (Omicron) | 0.78 (0.59, 0.96) | 0.53 | 0.60 (0.44, 0.76) | 0.78 | NA | NA |
| 23A (Omicron) | 0.54 (0.31, 0.78) | 0.56 | NA | NA | NA | NA |
| 23C (Omicron) | 0.58 (0.03, 1.13) | 0.30 | NA | NA | NA | NA |

**Table S7:** Comparison of regression slope coefficients and 95% confidence intervals (CI) and associated adjusted *R*^2^ identified between COVID-19 infection survey data and estimated wastewater prevalence (via aggregated SEPA wastewater data to J06000227) over different time periods corresponding to when a SARS-CoV-2 variant is above a cutoff threshold of total sampled SARS-Cov-2 genomes. NA indicates that the specified variant was not greater than the set threshold. All values reported to 2 decimal points

|  | 25% cutoff |  | 50% cutoff |  | 75% cutoff |  |
| Variant | Slope (CI) | *R*<sup>2</sup> | Slope (CI) | *R*<sup>2</sup> | Slope (CI) | *R*<sup>2</sup> |
|---|---|---|---|---|---|---|
| 20I (Alpha, V1) | 0.62 (0.34, 0.91) | 0.41 | 0.52 (0.26, 0.78) | 0.45 | 0.52 (0.26, 0.78) | 0.45 |
| 21J (Delta) | 0.13 (0.10, 0.16) | 0.39 | 0.13 (0.10, 0.16) | 0.39 | 0.12 (0.09, 0.15) | 0.40 |
| 21K (Omicron) | 0.55 (0.37, 0.73) | 0.53 | 0.63 (0.40, 0.87) | 0.54 | 0.58 (0.30, 0.85) | 0.53 |
| 21L (Omicron) | 0.51 (0.38, 0.64) | 0.52 | 0.49 (0.36, 0.62) | 0.54 | 0.48 (0.33, 0.63) | 0.53 |
| 22B (Omicron) | 0.60 (0.51, 0.69) | 0.67 | 0.58 (0.49, 0.67) | 0.67 | 0.55 (0.41, 0.68) | 0.59 |
| 22E (Omicron) | 0.86 (0.67, 1.05) | 0.58 | 0.64 (0.40, 0.87) | 0.67 | NA | NA |
| 23A (Omicron) | 0.79 (0.62, 0.96) | 0.85 | NA | NA | NA | NA |
| 23C (Omicron) | 0.92 (0.50, 1.33) | 0.68 | NA | NA | NA | NA |

**Table S8:** Comparison of regression slope coefficients and 95% confidence intervals (CI) and associated adjusted *R*^2^ identified between COVID-19 infection survey data and estimated wastewater prevalence (via aggregated SEPA wastewater data to J06000228) over different time periods corresponding to when a SARS-CoV-2 variant is above a cutoff threshold of total sampled SARS-Cov-2 genomes. NA indicates that the specified variant was not greater than the set threshold. All values reported to 2 decimal points

|  | 25% cutoff |  | 50% cutoff |  | 75% cutoff |  |
| Variant | Slope (CI) | *R*<sup>2</sup> | Slope (CI) | *R*<sup>2</sup> | Slope (CI) | *R*<sup>2</sup> |
|---|---|---|---|---|---|---|
| 20I (Alpha, V1) | 0.92 (0.45, 1.39) | 0.32 | 0.74 (0.39, 1.09) | 0.45 | 0.74 (0.39, 1.09) | 0.45 |
| 21J (Delta) | 0.28 (0.23, 0.32) | 0.46 | 0.27 (0.22, 0.33) | 0.46 | 0.27 (0.21, 0.32) | 0.45 |
| 21K (Omicron) | 1.05 (0.76, 1.35) | 0.55 | 1.20 (0.83, 1.57) | 0.57 | 1.06 (0.67, 1.45) | 0.58 |
| 21L (Omicron) | 0.86 (0.71, 1.01) | 0.65 | 0.85 (0.69, 1.00) | 0.67 | 0.84 (0.67, 1.00) | 0.67 |
| 22B (Omicron) | 0.82 (0.73, 0.90) | 0.77 | 0.82 (0.73, 0.91) | 0.78 | 0.90 (0.78, 1.02) | 0.80 |
| 22E (Omicron) | 0.76 (0.52, 0.99) | 0.40 | 0.58 (0.36, 0.81) | 0.62 | NA | NA |
| 23A (Omicron) | 0.91 (0.58, 1.25) | 0.61 | NA | NA | NA | NA |
| 23C (Omicron) | 0.59 (-0.11, 1.29) | 0.19 | NA | NA | NA | NA |

